# Biomarker-Defined Heterogeneity in NT-proBNP Response to Torsemide Versus Furosemide After Heart Failure Hospitalization: Results from the TRANSFORM-HF Ancillary Biomarker Study

**DOI:** 10.64898/2026.12.18.26368545

**Authors:** Lauren B. Cooper, Scott A. Bruce, Rebecca Lee, Sophia Lazcano, Stephen Seliger, Robert J. Mentz, Eric Velazquez, Kevin Anstrom, Stephen J. Greene, Christopher O’Connor, Gerin Stevens, Selim Krim, Kirkwood Adams, Christopher deFilippi

**Affiliations:** Northwell, Northwell Cardiovascular Institute, New Hyde Park, NY; Department of Statistics, Texas A&M University, College Station, TX; Department of Mathematics, California State University, Fullerton, CA; Department of Medicine, University of Maryland School of Medicine, Baltimore, MD; Department of Medicine, Duke University Medical Center, Durham, NC; Department of Medicine, Yale School of Medicine, New Haven, CT; Department of Biostatistics, University of North Carolina, Chapel Hill, NC; Inova Schar Heart and Vascular, Falls Church, VA; Ochsner Medical Center, John Ochsner Heart and Vascular Institute, New Orleans, LA; Department of Medicine, University of North Carolina, Chapel Hill, NC

**Author notes:** **Address for Correspondence:** Lauren Cooper, MD, MHS Northwell 2000 Marcus Avenue, Suite 300 New Hyde Park, NY 11042. **Funding:** This research was funded by Grant R01HL154768-01 from the National Institutes of Health.

**Keywords:** diuretics, biomarkers, heart failure

## Abstract

**Background:** In TRANSFORM-HF, use of torsemide did not improve clinical outcomes compared with furosemide after hospitalization for heart failure (HF). Whether baseline biomarker profiles identify differential biological response to loop diuretics is uncertain.

**Objectives:** This prospective ancillary study evaluated whether baseline biomarkers modified the association of torsemide versus furosemide with change in N-terminal pro–B-type natriuretic peptide (NT-proBNP) after HF hospitalization.

**Methods:** We measured biomarkers at discharge and 90 days for 305 participants discharged on torsemide or furosemide, 163 from TRANSFORM-HF randomized trial and 142 from an observational cohort. Primary outcome was change in NT-proBNP. Inverse probability weighting addressed nonrandom treatment assignment and loss to follow-up. Biomarker-by-treatment interactions were assessed in weighted models adjusted for age, race, sex, and baseline NT-proBNP.

**Results:** Mean age was 63, 30% were women, and median baseline NT-proBNP was 2,258 pg/mL. There was no difference in NT-proBNP change between groups from baseline to 90 days but torsemide was associated with greater NT-proBNP lowering among participants with lower baseline NT-proBNP and lower cystatin C and creatinine, whereas furosemide was associated with greater lowering among participants with higher baseline NT-proBNP, cystatin C, creatinine, or GDF15. Causal tree analysis identified a baseline NT-proBNP threshold near 1,000 pg/mL that separated differential responses.

**Conclusions:** Baseline biomarkers identified heterogeneity in 90-day NT-proBNP response to torsemide versus furosemide. Patients with higher baseline NT-proBNP and worse kidney function had a greater biomarker response to furosemide. These findings support further study of biomarker-defined subgroups to individualize loop diuretic strategy.

**Clinical Trial Registration:** NCT04702958

**Clinical Perspectives:** *What is New?:* Among patients discharged after a HF hospitalization, short term NT-proBNP response to loop diuretics differed meaningfully by baseline risk profile as measured by circulating biomarkers. Although furosemide and torsemide produced similar overall 90-day reductions in NT proBNP, patients with higher baseline NT proBNP, GDF 15, cystatin C, and creatinine—markers of congestion, inflammation, and renal dysfunction—experienced more substantial NT proBNP lowering with furosemide. Conversely, torsemide was more effective in patients with lower baseline biomarkers and better renal function. These findings suggest that diuretic responsiveness may be biologically heterogeneous and influenced by disease severity.

*What Are the Clinical Implications?:* Current loop diuretic selection in heart failure is generally not guided by biomarkers. These findings raise the possibility that circulating markers of congestion, renal dysfunction, and systemic stress could help identify patients more likely to respond to furosemide or torsemide after hospitalization. These results support further investigation of biomarker-guided loop diuretic selection as a precision medicine strategy to optimize decongestion and improve post-discharge management of heart failure.

## Introduction

The prevalence of heart failure (HF) is increasing in the United States and worldwide. While there is substantial supportive evidence for many guideline-directed therapies, there are limited data regarding one of the most commonly used classes of drugs in HF, loop diuretics.^1^ Loop diuretics including furosemide and torsemide remain the foundation of therapy for patients with HF and congestion, yet comparative effectiveness has only recently been evaluated.

The TRANSFORM-HF (ToRsemide compArisoN With furoSemide FORManagement of Heart Failure) study randomized 2859 patients hospitalized with acute HF to furosemide or torsemide at discharge, and found no differences in death or all cause hospitalizations over 12 months.^2^ The trial was designed as a pragmatic study powered for the primary clinical endpoint of all-cause mortality with no bio specimen collections or in-person follow-up.

To complement the TRANSFORM-HF trial, we conducted a prospective ancillary study assessing how cardiac-specific biomarkers are influenced by diuretic strategy. For patients discharged from a HF hospitalization and prescribed either furosemide or torsemide, circulating biomarkers were evaluated longitudinally from baseline (hospital discharge) to 90 days post-discharge.

We evaluated change in N-terminal pro brain natriuretic peptide (NT-proBNP), a surrogate of left-ventricular wall stress, from baseline to 90-days based on diuretic assignment.^3–5^ In addition, we investigated whether baseline biomarkers reflecting myocyte injury, systemic inflammation, frailty, and renal function modified the relative efficacy of each diuretic on longitudinal NT-proBNP reduction.

## Methods

### Study Design

This prospective ancillary study to TRANSFORM-HF initially enrolled a subset of patients who enrolled in TRANSFORM-HF. Briefly, eligible patients were adults with an LVEF ≤40% within 24 months prior, or with elevated natriuretic peptic levels, and a plan for outpatient oral loop diuretics upon hospital discharge. Exclusion criteria included dialysis, history of or plan for heart transplant or LVAD, pregnancy or breastfeeding, life expectancy <12 months, or hypersensitivity to loop diuretics. Ancillary study participants signed a separate consent for blood collection at study enrollment (or within 72 hours of hospital discharge) and at 90-days (± one-week). The 90-day follow-up was selected based on a sub-analysis of Guiding Evidence Based Therapy Using Biomarker Intensified Treatment in Heart Failure (GUIDE-IT) which NT-proBNP value was stable and prognostically relevant at 90 days, seemingly after most changes in ambulatory HF medical therapy had taken place.^6,7^

### Recruitment from TRANSFORM-HF trial

Thirteen TRANSFORM-HF sites participated in this ancillary study based on high enrollment and diverse demographics of participants. Enrollment in this study began in early 2021. The main TRANSFORM-HF study ended early on March 4, 2022, due to DSMB recommendations because the sample was sufficient to answer the primary research question. At that time, the ancillary study had enrolled 163 subjects.

### Additional Observational cohort

To ensure sufficient sample size for adequate power to answer the mechanistic questions, 6 sites participated in an observational extension registry using identical eligibility criteria, but without randomization of diuretic assignment.

The Inova Schar Heart and Vascular Institute served as the coordinating center for the ancillary study. All study sites had local IRB approval, see Ethics statement for additional information.

### Blood collection and analysis

Blood samples were collected at the time of enrollment and 90±7 days. Follow-up samples were either collected at the recruitment site or Quest laboratory collection sites. Samples collected at sites were centrifuged, separated into aliquots and shipped to the Inova Biocore research laboratory (Falls Church, Virginia) for testing. Samples collected at Quest were centrifuged and sent overnight at ∼4 C using frozen gel packs to the Inova Biocore laboratory and then aliquoted and stored at - 80 C until biomarker measurements.

Biomarkers analyzed included: NT-proBNP and high sensitivity troponin T (hs-cTnT) measured on the Cobas e602 (Roche Diagnostics, Indianapolis, IN). High sensitivity C-reactive protein (hs-CRP), hs-cTnI and creatinine using clinically available assays in the United States were measured on the Dimension ExL (Siemens Healthineers, Tarrytown, NY). Cystatin C and growth differentiation factor 15 (GDF-15) were measured by ELISA (R&D Systems, Minneapolis, MN) according to the manufacturer’s instructions. NT-proBNP is a cardiac specific measure of hemodynamic stress and has been shown to cross sectionally correlate with end-diastolic wall stress.(5) GDF-15 is a member of the transforming growth factor cytokine superfamily thought to be involved in regulation of development, cell differentiation, and tissue repair.^8^ hs-cTnI and T are markers of myocardial injury. Hs-CRP is a robust prognostic biomarker of general inflammation.^9^ Cystatin C is an alternative renal function marker produced by all nucleated cells and less dependent on muscle mass compared to serum creatinine.^10^ All measurements were performed at the Inova Biocore Laboratory.

### Outcomes

The primary outcome was change in NT-proBNP from discharge to 90-days. The secondary outcome was the proportion of patients who achieved NT-pro BNP <1000pg/mL at follow up.

### Analyses

Because this ancillary study combined randomized (n = 163) and observational (n = 142) participants and had 35% without follow up data, two potential sources of bias were present: (1) confounding due to non-random diuretic assignment in the observational cohort, and (2) selection bias due to differential dropout (loss to follow-up or death). Inverse probability weighting (IPW) was used to address both sources of bias. Two separate propensity score models were fit, one for the probability of treatment assignment and one for the probability of dropout, and the resulting weights were combined by multiplication to produce a single composite weight for each participant.

### Inverse Probability of Treatment Weighting

Inverse probability of treatment weights (IPTW) adjusted for confounding due to non-random diuretic assignment in the observational cohort, following the propensity score framework of Rosenbaum and Rubin.^11^ The propensity score was defined as the conditional probability of receiving torsemide (versus furosemide) given baseline covariates, and in the resulting IPTW weighted population, diuretic assignment was independent of measured baseline covariates under assumptions of consistency, exchangeability, positivity, and correct specification of the treatment model. For participants enrolled in the randomized cohort, the probability of receiving their assigned diuretic (furosemide or torsemide) was fixed at 0.5, reflecting 1:1 randomization.

For participants in the observational cohort, the propensity score was estimated using an eXtreme Gradient Boosting (XGBoost) classification model. Covariates included demographics, cardiovascular risk factors, medical history, and baseline biomarker levels listed in Table 1 as well as the enrollment site. To mitigate modest class imbalance between torsemide and furosemide, the model upweighted the minority treatment class during training, and hyperparameters (e.g., number of trees, tree depth, subsampling fractions, and minimum child weight) were selected using grid search with stratified K-fold cross-validation, optimizing the F1 score.

**Table 1.** Baseline Patient Characteristics (Unweighted Analysis)

| **Variable** | **Overall<br>N = 305\*** | **Furosemide<br>N = 169\*** | **Torsemide<br>N = 136\*** | **p-value†<sup>2</sup>** |
|---|---|---|---|---|
| Participant in Randomized Study | 163 (53%) | 78 (46%) | 85 (63%) | 0.006 |
| Age |  |  |  | 0.08 |
| Mean (SD) | 63 (14) | 64 (14) | 62 (14) |  |
| Sex |  |  |  | 0.5 |
| Female | 93 (30%) | 49 (29%) | 44 (32%) |  |
| Male | 212 (70%) | 120 (71%) | 92 (68%) |  |
| Race |  |  |  | 0.5 |
| Asian | 15 (4.9%) | 6 (3.6%) | 9 (6.6%) |  |
| Black | 95 (31%) | 50 (30%) | 45 (33%) |  |
| Caucasian | 152 (50%) | 89 (53%) | 63 (46%) |  |
| Other | 43 (14%) | 24 (14%) | 19 (14%) |  |
| Ethnicity |  |  |  | 0.9 |
| Hispanic or Latino | 36 (12%) | 19 (11%) | 17 (13%) |  |
| Not Hispanic or Latino | 269 (88%) | 150 (89%) | 119 (88%) |  |
| Diabetes | 148 (49%) | 80 (47%) | 68 (50%) | 0.6 |
| Atrial Fibrillation or Atrial Flutter | 136 (45%) | 80 (47%) | 56 (41%) | 0.3 |
| CABG | 34 (11%) | 19 (11%) | 15 (11%) | >0.9 |
| Coronary Artery Disease | 153 (50%) | 86 (51%) | 67 (49%) | 0.8 |
| Chronic Kidney Disease | 104 (34%) | 50 (30%) | 54 (40%) | 0.07 |
| Chronic Lung Disease including COPD | 54 (18%) | 26 (15%) | 28 (21%) | 0.3 |
| Hypertension | 249 (82%) | 141 (83%) | 108 (80%) | 0.5 |
| (Missing) | 1 | 0 | 1 |  |
| Hypercholesterolemia | 136 (45%) | 74 (44%) | 62 (46%) | 0.8 |
| Myocardial Infarction | 81 (27%) | 48 (28%) | 33 (24%) | 0.4 |
| Peripheral Artery Disease | 24 (7.9%) | 16 (9.5%) | 8 (5.9%) | 0.3 |
| Prior PCI | 60 (20%) | 34 (20%) | 26 (19%) | 0.9 |
| History of Smoking |  |  |  | 0.09 |
| Current | 39 (13%) | 28 (17%) | 11 (8.1%) |  |
| Former | 111 (36%) | 59 (35%) | 52 (38%) |  |
| Never | 155 (51%) | 82 (49%) | 73 (54%) |  |
| Stroke TIA | 31 (10%) | 19 (11%) | 12 (8.8%) | 0.6 |
| Prior HF | 206 (68%) | 111 (66%) | 95 (70%) | 0.5 |
| Patient Prescribed Oral Loop Prior to Hospitalization | 196 (64%) | 111 (66%) | 85 (63%) | 0.6 |
| No 90-day follow-up | 106 (35%) | 54 (32%) | 52 (38%) | 0.3 |
| **Baseline biomarker results** |  |  |  |  |
| NT-ProBNP (pg/mL) |  |  |  | 0.6 |
| Median (Q1, Q3) | 2258 (1000, 5225) | 2307 (1013, 5,225) | 1996 (898, 5170) |  |
| (Missing) | 5 | 1 | 4 |  |
| Hs-cTnI (ng/L) |  |  |  | 0.8 |
| Median (Q1, Q3) | 33 (19, 89) | 31 (18, 107) | 33 (19, 74) |  |
| (Missing) | 6 | 2 | 4 |  |
| Hs-cTnT (ng/L) |  |  |  | >0.9 |
| Median (Q1, Q3) | 39 (25, 68) | 38 (25, 69) | 40 (25, 65) |  |
| (Missing) | 5 | 1 | 4 |  |
| Cystatin C (mg/L) |  |  |  | 0.064 |
| Median (Q1, Q3) | 1.30 (1.02, 2.01) | 1.23 (1.00, 1.87) | 1.38 (1.07, 2.24) |  |
| (Missing) | 6 | 2 | 4 |  |
| Creatinine (mg/dL) |  |  |  | 0.041 |
| Median (Q1, Q3) | 1.47 (1.15, 1.95) | 1.41 (1.13, 1.88) | 1.54 (1.23, 2.18) |  |
| (Missing) | 9 | 4 | 5 |  |
| Hs-CRP (mg/L) |  |  |  | >0.9 |
| Median (Q1, Q3) | 12 (5, 91) | 12 (5, 91) | 12 (5, 91) |  |
| (Missing) | 9 | 3 | 6 |  |
| GDF-15 (pg/mL) |  |  |  | 0.036 |
| Median (Q1, Q3) | 3105 (1964, 4675) | 2908 (1890, 4213) | 3393 (2213, 5203) |  |
| (Missing) | 5 | 1 | 4 |  |

Abbreviations: CABG, coronary artery bypass grafting; COPD, chronic obstructive lung disease; CRP, C-reactive protein; cTn, Cardiac troponin; GDF-15, Growth Differentiation Factor 15; hs, high sensitivity; Q, quartile; NT-proBNP, N-terminal pro–brain natriuretic peptide; PCI, percutaneous coronary intervention; TIA, transient ischemic attack.
\*: n (%)
†: Fisher's exact test; Wilcoxon rank sum test

### Inverse Probability of Dropout Weighting

Inverse probability of censoring weights (IPCW) were used to correct for selection bias due to differential dropout, under a missing at random (MAR) assumption; that is, conditional on observed baseline covariates, the probability of returning for the 90-day follow-up visit is independent of the unobserved follow-up NT-proBNP. A separate XGBoost classification model was fitted to estimate each participant’s probability of dropping out (i.e., not providing a 90-day blood sample). Covariates in the dropout model included the same baseline site, demographic, clinical and biomarker variables as in the treatment model, as well as diuretic treatment group, and an indicator of enrollment in the randomized ancillary study. As in the treatment model, the minority outcome class (dropout vs no dropout) was upweighted during training to account for outcome imbalance. Hyperparameters were selected via grid-search cross-validation using the same candidate grid as for the treatment model, again optimizing the F1 score.

### Construction of Combined Weights

For each participant who completed the follow-up, the final IP weight was calculated as the product of the inverse probability of receiving the observed diuretic assignment and the inverse probability of not dropping out. Specifically, for participant i with baseline covariates **X**_i_, the combined weight was

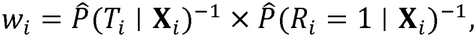

where **T**_i_ denotes the observed diuretic (torsemide or furosemide) and R_i_ = 1 indicates providing a 90-day follow-up-blood sample.

### Regression Analyses

The primary continuous outcome was the change in NT-proBNP from hospital discharge (baseline) to 90-day follow-up, analyzed on the log2 scale so that regression coefficients can be interpreted approximately as proportional changes. We fit IPW-weighted linear regression models, using the combined treatment and dropout weights described above. All models included age, race, sex, and baseline log2 NT-proBNP as core covariates.

A base model estimated the association between diuretic assignment (torsemide vs furosemide) and 90-day log2 change in NT-proBNP. We then fit a series of biomarker-specific models that each added a single baseline biomarker level (NT-proBNP, GDF-15, hs-CRP, hs-cTnT, hs-cTnI, Cystatin C, or creatinine) to the core model to evaluate whether that biomarker modified the effect of diuretic assignment on NT-proBNP response. Each biomarker-specific model included a diuretic-by-biomarker interaction term to test for effect modification. The significance of effect modification was evaluated using the p-value for the interaction term, and treatment-specific mean changes in NT-proBNP were estimated as a function of baseline biomarker level for each model. While the propensity score IPW accounted for the influence of some participants being part of the randomized trial and some being part of the observational study, we additionally performed a sensitivity analysis including only the RCT participants.

The secondary outcome was NT-proBNP <1000 pg/mL at follow-up. We fit IPW-weighted logistic regression models with the same combined treatment and dropout weights used in the linear regression analyses described above. All models included age, race, sex, and baseline log2 NT-proBNP as core covariates, mirroring the linear models for continuous NT-proBNP change.

A base logistic model estimated the association between diuretic assignment (torsemide vs furosemide) and the log-odds of having NT-proBNP <1000 pg/mL at 90 days, adjusted for age, race, sex, and baseline NT-proBNP. For each baseline biomarker, we then fit a corresponding biomarker-specific model that added the baseline log2 biomarker value and a diuretic-by-biomarker interaction term. The primary estimate from these models was the treatment-specific log odds ratio ([OR]torsemide vs furosemide) of achieving NT-proBNP <1000 pg/mL at 90-days as a function of baseline biomarker level.

We applied the Benjamini–Hochberg (BH) procedure to the seven biomarker-by-treatment interaction p-values for each outcome separately.

### Causal Tree Subgroup Analyses

To identify clinically interpretable subgroups with heterogeneous diuretic effects, we used a tree-based method that partitions patients into subgroups with differing estimated treatment effects while accounting for inverse probability weights.^12^ We trimmed NT-proBNP change at the 1st and 99th percentiles to limit the influence of extreme values and improve model stability, resulting in the exclusion of six observations. All trees were fit using the combined IP weights and treatment indicator, with a minimum IPW-weighted size of 25 per treatment arm, a maximum depth of 3, and 10-fold cross-validation with honest splitting; the final trees were pruned based on cross-validated-error.

We fit two causal trees with change in NT-proBNP from baseline to 90 days (pg/mL) as the outcome to account for baseline left ventricular wall stress and renal function. The first model used baseline NT-proBNP and Cystatin C as splitting variables, and the second used baseline NT-proBNP and creatinine. In each terminal node, the estimated treatment effect represents the IPW weighted difference in mean 90-day change in NT-proBNP between torsemide and furosemide, conditional on the subgroup defined by the baseline biomarker thresholds.

All analyses were conducted using R (version 4.3.0; R Foundation for Statistical Computing, Vienna, Austria), including implementation of inverse probability weighting, IPW-weighted regression models for continuous and binary NT-proBNP outcomes, causal tree subgroup analyses, and creation of visualizations and summary tables. Propensity score models used to construct the inverse probability weights were developed with gradient boosted trees implemented in Python using the xgboost library. Annotated code illustrating the analysis workflow and generation of figures and tables, but not individual level data, is available to provide additional detail on implementation and to support adaptation of these methods in future work (https://doi.org/10.5281/zenodo.23431682).^13^

## Results

*Baseline Characteristics:* Among 305 participants (163 randomized; 142 observational), 169 were discharged on torsemide (**Figure 1**). Mean age was 63 years, 70% were male and 50% were Caucasian (**Table 1**). Overall, 49% had diabetes, 50% had coronary artery disease, and 34% had chronic kidney disease, with no significant demographic or comorbidity differences between the diuretic groups. Most participants had a prior HF diagnosis (68%). Median baseline NT-proBNP was 2258 pg/mL (quartile 1[Q1]:1000, quartile 3[Q3]:5225). Furosemide patients had lower baseline median creatinine (1.41 vs. 1.54 mg/dL), and median GDF15 (2908 vs 3393 pg/mL), but similar median hs-cTnI and T, hs-CRP, and NT-proBNP.

**Figure 1:**
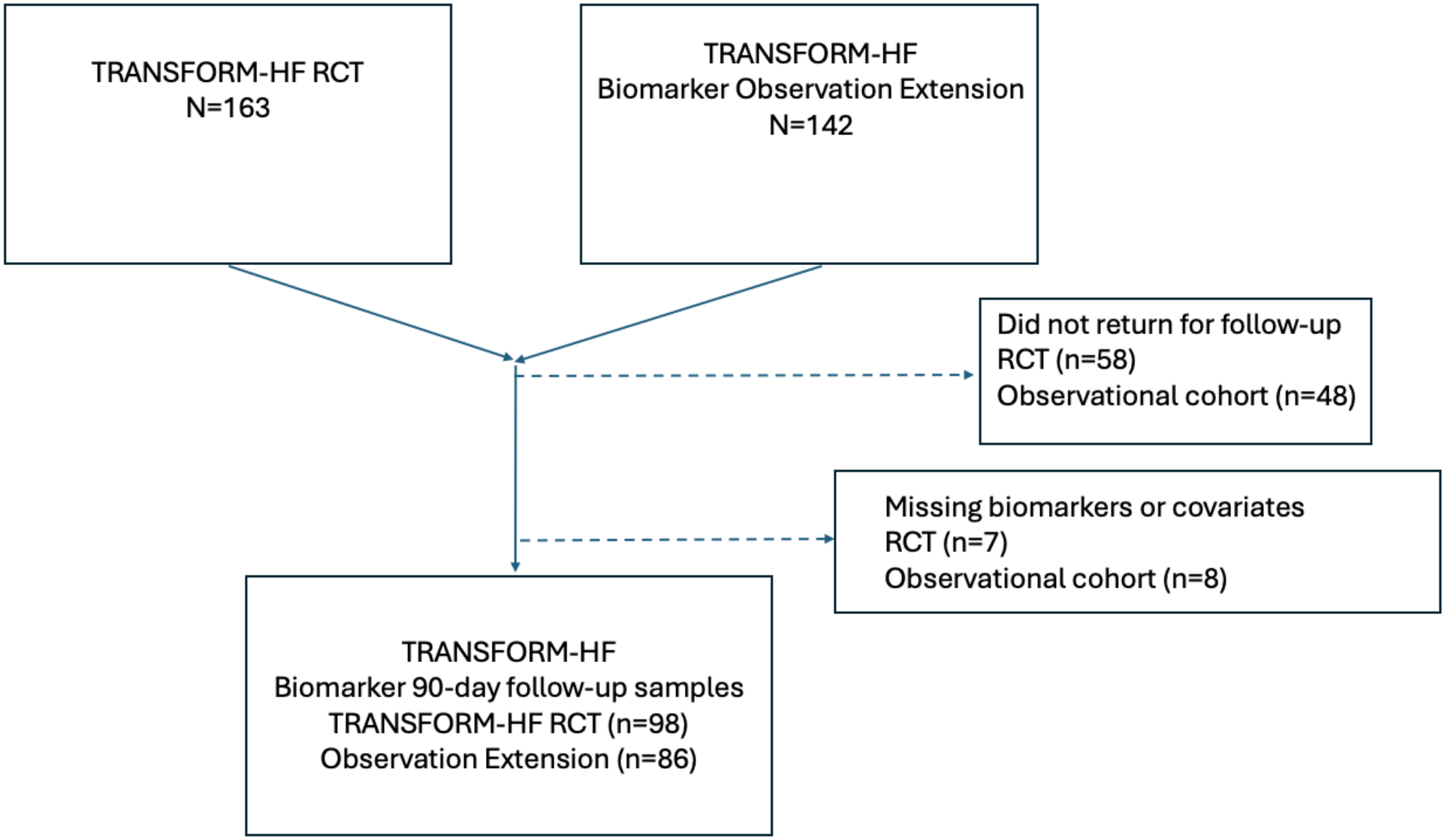
**Consort Diagram**

Among the 184 participants with 90-day blood samples, baseline characteristics were similar to the full cohort except the median baseline NT-proBNP was 1922 (1007,5035) pg/mL versus 2258 (1000, 5225) pg/mL in the full study population (**Supplemental Table 1**). Baseline NT-proBNP was comparable between randomized and observational participants (**Supplemental Figure 1**). Further comparisons of treatment groups were performed after balancing the clinical and biomarker characteristics with IPW (**Supplemental Table 2**).

### Regression Analyses

First, we compared the change in NT-proBNP concentrations between diuretic groups from hospital discharge to 90 days. The IP-weighted median 90-day decrease in NT-proBNP was 404 (Q1:-181, Q3:1423) pg/mL in the torsemide cohort and 531 (Q1:-325,Q3:2291) pg/mL in the furosemide cohort (p=0.74). We observed a significant (unadjusted p=0.008; BH-adjusted p=0.015) interaction between baseline NT-proBNP and diuretic treatment on 90-day change in NT-proBNP. Specifically, among those with a lower baseline NT-proBNP, torsemide was associated with a greater reduction in NT-proBNP, whereas among those with a higher baseline NT-proBNP, furosemide was associated with a greater reduction in NT-proBNP (**Table 2**; **Figure 2, Panel A**). We evaluated if the effect of diuretic treatment on change in NT-proBNP was modified by other biomarkers. Baseline GDF-15 modified the diuretic-induced reduction in NT-proBNP (unadjusted p=0.005 for test of interaction; BH-adjusted p=0.015), with greater reductions in 90-day NT-proBNP levels with torsemide in participants with lower baseline GDF15 but greater reduction with furosemide in participants with a higher baseline GDF15 (**Table 2**; **Figure 2, Panel B**). Similar interactions were observed for cystatin C and creatinine. (**Table 2**; **Figure 2, Panels F and G**). Reductions in NT-proBNP were greater for torsemide vs. furosemide in those with lower levels of kidney function markers, and greater for furosemide vs. torsemide in those with higher levels of these markers. No significant interactions were seen for hs-CRP, hs-cTnI, and hs-cTnT. Sensitivity analysis restricted to randomized participants yielded consistent results (**Supplemental Table 3 and Supplemental Figure 2**). We next evaluated the probability of achieving NT-proBNP <1000pg/ml at 90-days. Overall, 44.0% of participants met this threshold (44.8% torsemide, 43.2% furosemide, p=0.73). Treatment effects varied by baseline biomarker levels. (**Table 3**, **Figure 3).**

**Figure 2.**
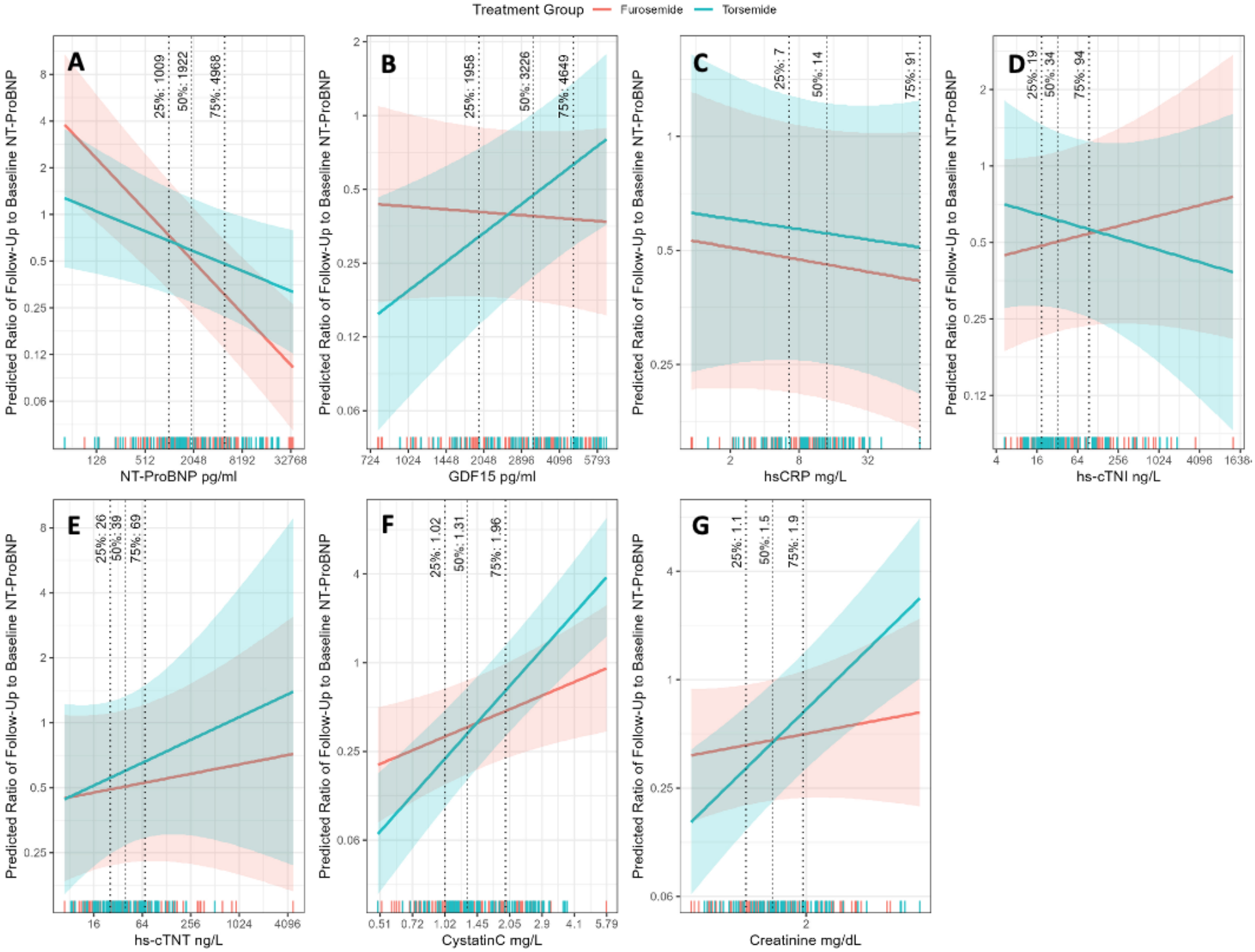
Ratio of 90-day follow-up to baseline NT-proBNP by treatment based on baseline biomarker. Treatment Group: Furosemide RED line, Torsemide BLUE line. Vertical reference lines mark the 25th, 50th, and 75th percentiles of raw baseline biomarker concentrations

**Figure 3.**
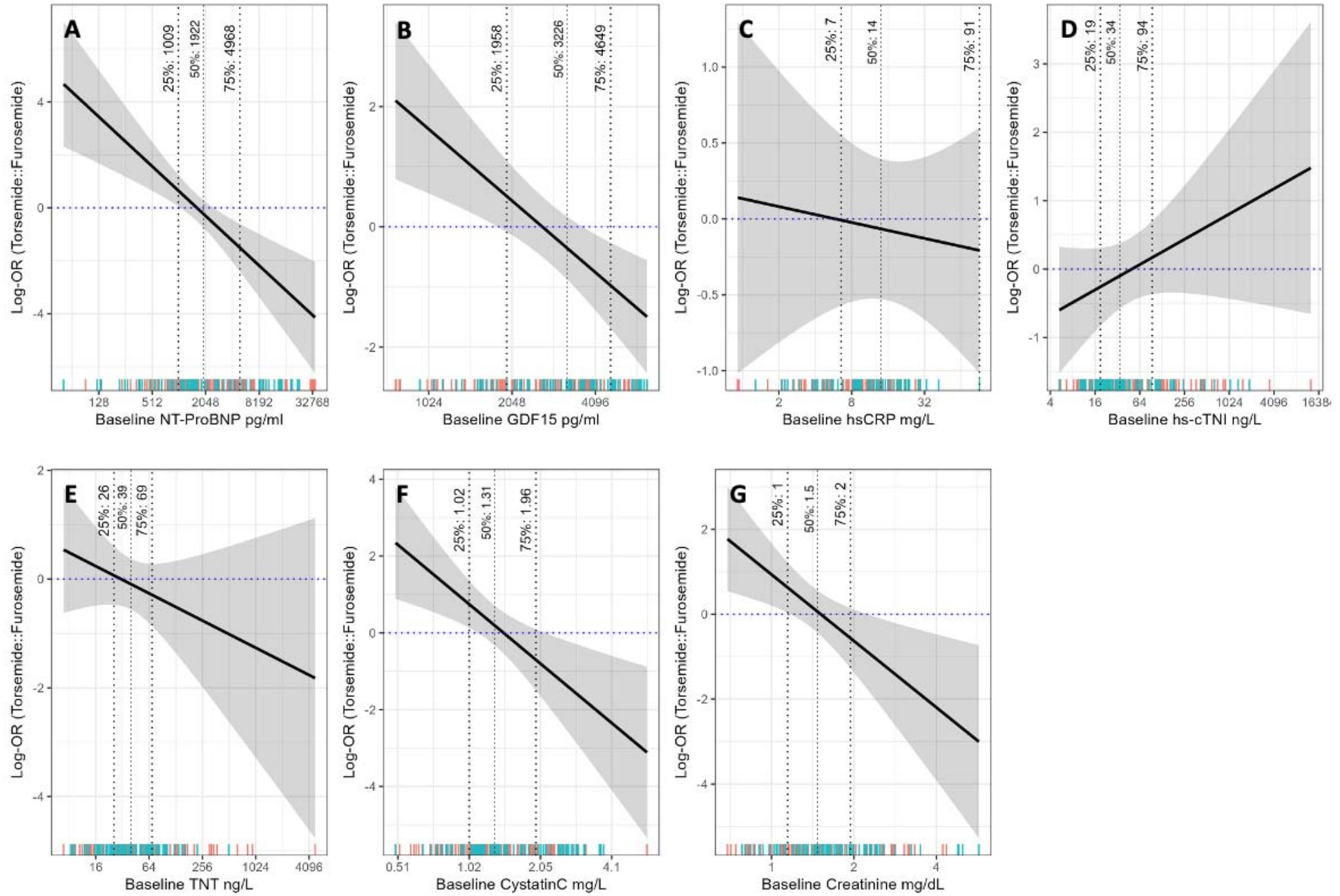
Log odds ratio (torsemide:furosemide) of NT-proBNP <1000 pg/mL at 90-day follow-up per baseline biomarker level. Vertical reference lines mark the 25th, 50th, and 75th percentiles of raw baseline biomarker concentrations.

**Table 2:** Linear Regression estimated 90-day change in NT-proBNP concentration at the 25^th^, 50^th^, and 75^th^ percentile of the baseline biomarkers concentration.*

| **Biomarker** | **Change in NT-proBNP at the 25<sup>th</sup>% of the biomarker†** | **Change in NT-proBNP at the 50<sup>th</sup>% of the biomarker†** | **Change in NT-proBNP at the 75<sup>th</sup>% of the biomarker†** | **p-value main effect** | **p-value interaction with treatment** | **BH-adjusted interaction p-value‡** |
|---|---|---|---|---|---|---|
| NT-proBNP (ng/L) |  |  |  | <.001 | 0.008 | 0.015 |
| Furosemide | -270 (-679, 649) | -934 (-1475, 264) | -3459 (-4295, -1582) |  |  |  |
| Torsemide | -328 (-698, 484) | -790 (-1398, 525) | -2580 (-3877, 261) |  |  |  |
| Hs-cTnI |  |  |  | 0.21 | 0.30 | 0.422 |
| Furosemide | -1072 (-1639, 212) | -1032 (-1618, 292) | -955 (-1594, 512) |  |  |  |
| Torsemide | -751 (-1499, 951) | -811 (-1510, 739) | -911 (-1557, 525) |  |  |  |
| Hs-cTnT |  |  |  | 0.39 | 0.62 | 0.725 |
| Furosemide | -1060 (-1631, 227) | -1028 (-1617, 304) | -984 (-1608, 457) |  |  |  |
| Torsemide | -924 (-1570, 528) | -834 (-1520, 682) | -705 (-1473, 1028) |  |  |  |
| Cystatin C |  |  |  | 0.93 | 0.003 | 0.015 |
| Furosemide | -1428 (-1775, -694) | -1321 (-1717, -499) | -1105 (-1618, -29) |  |  |  |
| Torsemide | -1620 (-1867, -1094) | -1391 (-1748, -655) | -739 (-1424, 653) |  |  |  |
| Creatinine |  |  |  | 0.58 | 0.007 | 0.015 |
| Furosemide | -1182 (-1667, -137) | -1121 (-1640, 3) | -1050 (-1625, 245) |  |  |  |
| Torsemide | -1415 (-1781, -608) | -1142 (-1643, -74) | -716 (-1441, 822) |  |  |  |
| Hs-CRP |  |  |  | 0.33 | 0.95 | 0.953 |
| Furosemide | -1088 (-1645, 174) | -1127 (-1663, 89) | -1219 (-1736, 61) |  |  |  |
| Torsemide | -888 (-1550, 591) | -928 (-1561, 470) | -1023 (-1651, 510) |  |  |  |
| GDF-15 |  |  |  | 0.024 | 0.005 | 0.015 |
| Furosemide | -1242 (-1705, -216) | -1274 (-1720, -284) | -1298 (-1743, -274) |  |  |  |
| Torsemide | -1417 (-1794, -552) | -1097 (-1626, 42) | -770 (-1475, 751) |  |  |  |

Abbreviations as in Table 1
\*: Adjusted for age, race, sex and baseline NT-proBNP.
†: See Figure 2 for 25<sup>th</sup>, 50<sup>th</sup>, and 75<sup>th</sup> percentile values for each biomarker. Concentration are shown as the median change (95% confidence intervals). Estimated changes at the 25th, 50th, and 75th percentiles are presented with model-based 95% confidence intervals.
‡: BH-adjusted p-values use the Benjamini–Hochberg procedure for the seven biomarker-by-treatment interaction tests in this table.

**Table 3:**
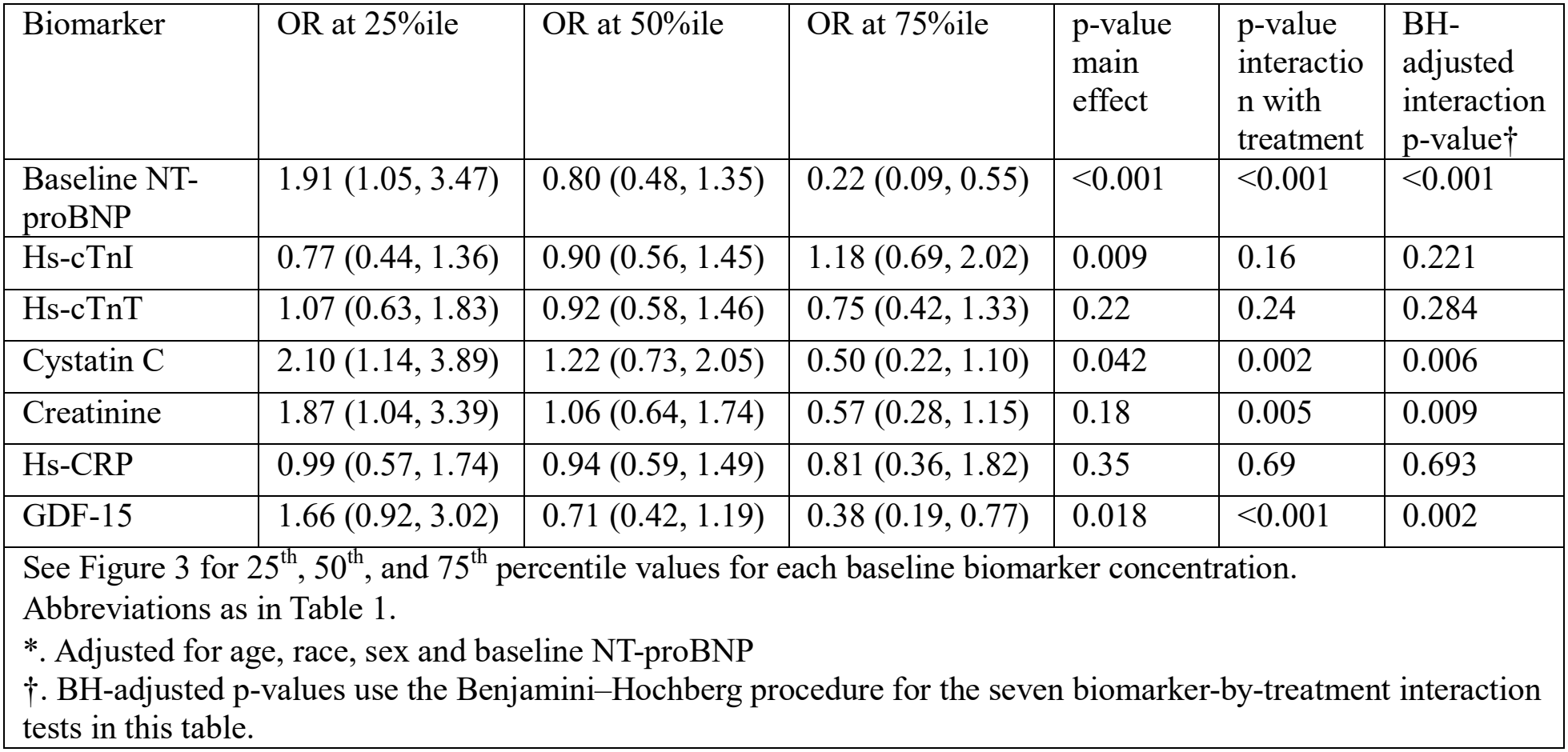
Odds ratio of 90-day Follow-Up NT-proBNP <1000 pg/mL comparing torsemide to furosemide.*

| Biomarker | OR at 25%ile | OR at 50%ile | OR at 75%ile | p-value main effect | p-value interaction with treatment | BH-adjusted interaction p-value† |
|---|---|---|---|---|---|---|
| Baseline NT-proBNP | 1.91 (1.05, 3.47) | 0.80 (0.48, 1.35) | 0.22 (0.09, 0.55) | <0.001 | <0.001 | <0.001 |
| Hs-cTnI | 0.77 (0.44, 1.36) | 0.90 (0.56, 1.45) | 1.18 (0.69, 2.02) | 0.009 | 0.16 | 0.221 |
| Hs-cTnT | 1.07 (0.63, 1.83) | 0.92 (0.58, 1.46) | 0.75 (0.42, 1.33) | 0.22 | 0.24 | 0.284 |
| Cystatin C | 2.10 (1.14, 3.89) | 1.22 (0.73, 2.05) | 0.50 (0.22, 1.10) | 0.042 | 0.002 | 0.006 |
| Creatinine | 1.87 (1.04, 3.39) | 1.06 (0.64, 1.74) | 0.57 (0.28, 1.15) | 0.18 | 0.005 | 0.009 |
| Hs-CRP | 0.99 (0.57, 1.74) | 0.94 (0.59, 1.49) | 0.81 (0.36, 1.82) | 0.35 | 0.69 | 0.693 |
| GDF-15 | 1.66 (0.92, 3.02) | 0.71 (0.42, 1.19) | 0.38 (0.19, 0.77) | 0.018 | <0.001 | 0.002 |

See Figure 3 for 25<sup>th</sup>, 50<sup>th</sup>, and 75<sup>th</sup> percentile values for each baseline biomarker concentration.
Abbreviations as in Table 1.
\*. Adjusted for age, race, sex and baseline NT-proBNP
†. BH-adjusted p-values use the Benjamini–Hochberg procedure for the seven biomarker-by-treatment interaction tests in this table.

After IP adjustment and accounting for age, race, and sex, at lower NT-proBNP, torsemide was associated with a higher odds of follow-up NT-proBNP <1000 pg/mL (e.g., at 25%ile baseline NT-proBNP, OR=1.91, 95%CI: 1.05, 3.47; **Table 3**; **Figure 3, Panel A**). In contrast, at higher baseline NT-proBNP, torsemide was associated with lower odds of follow-up NT-proBNP <1000 pg/ml (e.g., at 75%ile baseline NT-proBNP, OR=0.22, 95%CI: 0.09, 0.55). Similar patterns were observed for GDF-15 (at 25%ile baseline GDF-15, OR 1.66, 95%CI 0.92, 3.02; unadjusted p<0.001 for GDF-15 by treatment interaction; BH-adjusted p=0.002, **Figure 3, Panel B**). At lower baseline levels of Cystatin C and Creatinine, treatment with torsemide was associated with follow up NT-proBNP <1000pg/ml (at 25%ile baseline Cystatin C, OR 2.10, 95%CI: 1.14, 3.89; at 25%ile baseline Creatinine, OR 1.87, 95%CI: 1.04, 3.39; **Figure 3, Panels F and G**). For higher baseline cystatin C and creatinine, torsemide was not associated with a significantly lower OR of follow-up NT-proBNP < 1000 pg/mL.

*Causal Tree Subgroup Analyses:*

Causal trees integrating NT-proBNP with renal biomarkers identified subgroups with differential treatment response (**Figure 4**).

**Figure 4:**
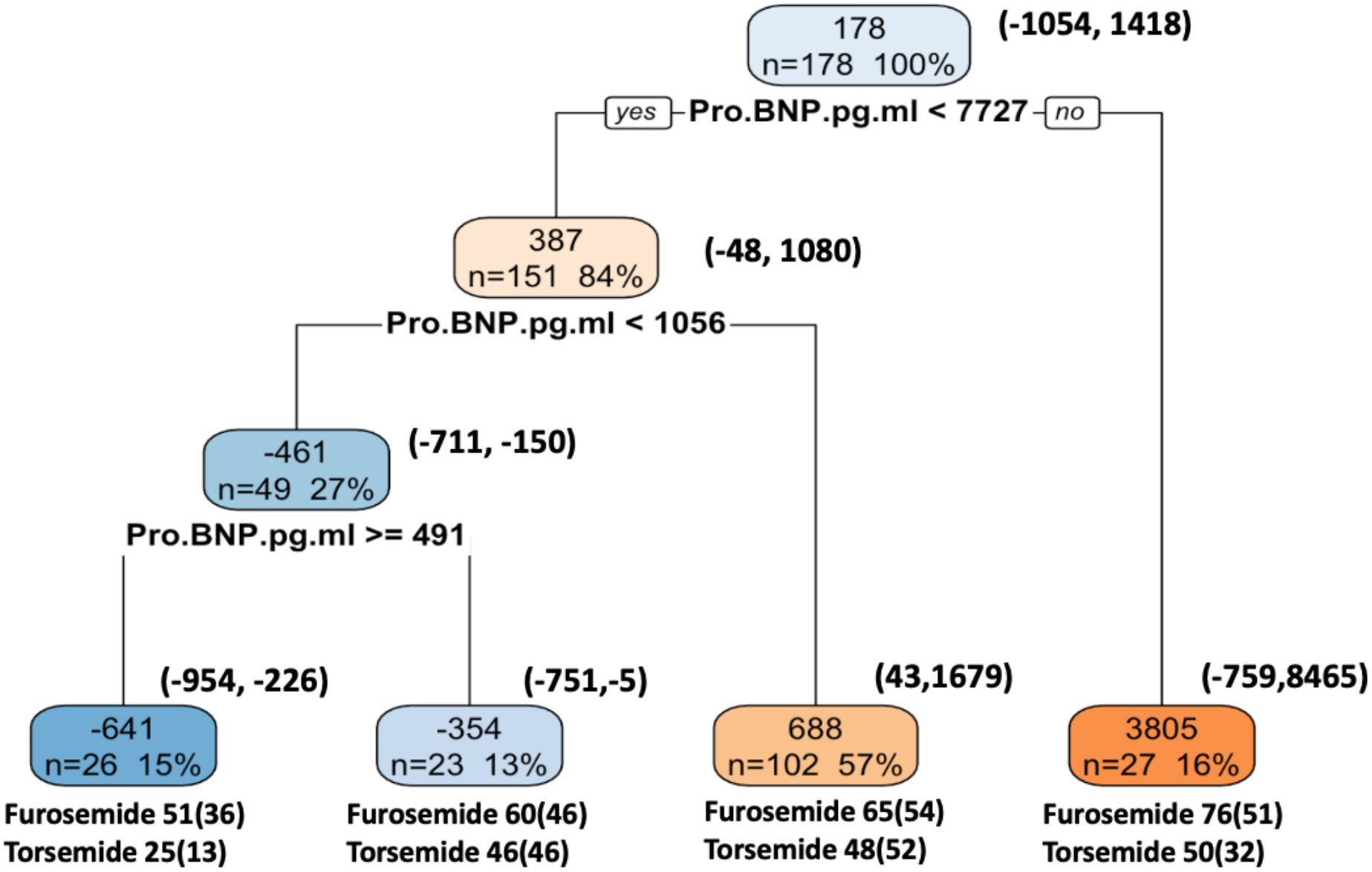
Classification and Regression Tree (CART) Analyses. Analyses to identify optimal biomarker cut points assess the association of a baseline measure of congestion and renal function on subsequent biomarker evidence of decongestion based on diuretic assignment. Values shown in individual leaves are the average change in torsemide – the average change in furosemide. To the right of each leaf are the 95% CI for the difference in 90-day change based on treatment assignment. The mean (SD) dose in mg/day for each diuretic are shown for each terminal leaf. Blue = Greater decrease in NT-proBNP with torsemide versus furosemide. Orange = Greater decrease in NT-proBNP with furosemide versus torsemide. **Figure 4a. CART analysis of baseline NT-proBNP and Cystatin C**^1^ **for decongestion based on diuretic assignment. 1. Cystatin C was not selected by the CART analysis.**

**Figure 4b.**
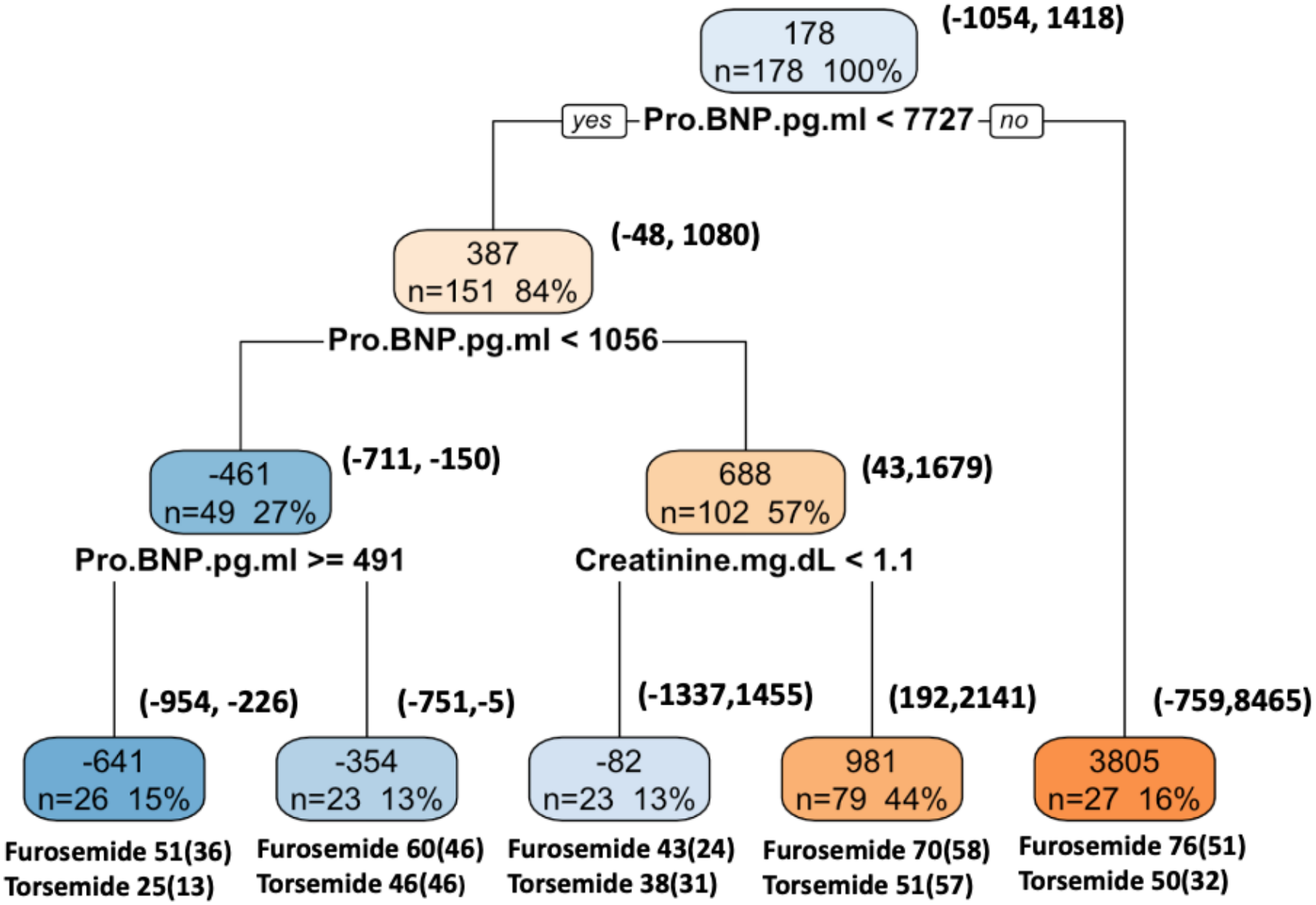
**CART analysis of baseline NT-proBNP and Creatinine for decongestion based on diuretic assignment.**

Although overall 90-day NT-proBNP change did not differ by treatment, baseline NT-proBNP strongly modified response. For NT-proBNP ≥1056 pg/mL, furosemide was associated with greater NT-proBNP reduction; for NT-proBNP <1056 pg/mL, torsemide was favored. Cystatin C did not contribute additional discriminatory value (**Figure 4A**). The ratio of mean daily dose of furosemide versus torsemide was 1.47 among patients with NT-proBNP <1056 pg/mL and 1.36 among those with NT-proBNP ≥ 1056 pg/mL, with no evidence that these ratios of doses differed by baseline NT-proBNP group (p = 0.86).

In the clinical decision tree with baseline NT-proBNP and creatinine, for participants with baseline NT-proBNP < 1056, torsemide was associated with a greater 90-day decrease in NT-proBNP irrespective of creatinine. For NT-proBNP ≥7727 pg/mL, furosemide showed greater efficacy. For intermediate baseline NT-proBNP values (1056-7726), higher creatinine (>1.1 mg/dL) was associated with greater efficacy for furosemide to lower 90-day NT-proBNP levels (**Figure 4B**). Dose ratios remained similar across subgroups.

## Discussion

For patients discharged after hospitalization for acute HF, treatment with furosemide or torsemide resulted in similar 90-day reductions of NT-proBNP, though their relative effects varied by baseline biomarker concentrations and renal function. Torsemide lowered NT-proBNP more effectively in patients with lower discharge NT-proBNP, whereas furosemide was more effective in those with higher baseline NT-proBNP. This pattern was consistent across cardiac and renal biomarkers with significant interactions between baseline biomarker levels and diuretic treatment. Torsemide appeared more potent only for those with lower GDF-15, cystatin C and creatinine suggesting that furosemide may be more effective in patients discharged with more congestion, and worse renal function. These findings were not explained by differences in dosing ratios.

Torsemide is often considered more bioavailable and potent than furosemide, and has anti-aldosteronergic and anti-kaliuretic effects, leading to improvements in ventricular wall stress, amelioration of sympathetic nervous system activity, direct vasodilation, and reductions in detrimental myocardial fibrosis.^14–25^ Despite these potential advantages of torsemide, the TRANSFORM-HF trial found no difference in clinical outcomes between the diuretics in both the main study and in a post-hoc analysis of on-treatment effects.^2,26^. Further, additional analyses showed no difference in outcomes regardless of ejection fraction or baseline renal function.^27,28^

Ancillary pharmacokinetic and pharmacodynamic analyses showed torsemide caused greater natriuresis but also more neurohormonal activation and renal dysfunction.^29^ While torsemide had better plasma bioavailability than furosemide, furosemide had greater kidney bioavailability – that is, more furosemide reached the site of action on the luminal surface of the renal tubules.

And while torsemide had a longer plasma half-life, furosemide had a more prolonged delivery to the kidney and a longer duration of action. Our results align with these findings, demonstrating greater NT-proBNP reduction with furosemide in patients with higher baseline NT-pro-BNP, GDF-15, cystatin C, and creatinine.

NT-proBNP is strongly associated with outcomes in patients with HF, and levels at the time of hospital discharge can be used to predict cardiac death and all-cause mortality.^30,31^ Understanding that different diuretics had varying effect on 90-day change in NT-proBNP levels stratified by several baseline biomarkers may provide insight into the results of the main TRANSFORM-HF study and post-hoc analyses. While the main TRANSFORM-HF study showed that overall, treatment with these diuretics did not result in different clinical outcomes, our study suggests that different subsets of patients identified by their biomarker profile may respond better to one diuretic compared to another, at least based on short-term decongestion.

Specifically, patients with seemingly less congestion at discharge, reflected by baseline NT-proBNP <1056 pg/ml, showed a greater decrease in NT-proBNP with torsemide, but patients with higher baseline levels were more responsive to furosemide. This differential effect was seemingly further augmented in the presence of worse renal function with baseline creatinine >1.1 mg/dL. Further, patients with increased inflammatory markers were more responsive to furosemide. GDF-15, an inflammatory marker, is increased in patients with HF, and is an independent predictor of mortality and HF hospitalizations, even after adjusting for clinical characteristics and other biomarkers including NT-proBNP.^32–35^ Similar to NT-proBNP, GDF-15 levels correlate with the stage of disease in HF.^36^ In this study, there was a significant interaction between baseline GDF-15 level and diuretic assignment on subsequent reduction in NT-proBNP. Patients with lower GDF-15 had a greater NT-proBNP response when they were treated with torsemide, while those with higher GDF-15 had a greater NT-proBNP response to furosemide.

The results of our study must be taken in the context of several limitations. First, the limitations in the main TRANSFORM-HF study apply to our subset of patients—the sample size was smaller than originally planned, there was a high rate of patient withdrawals and loss to follow up, there was diuretic discontinuation and crossover during the follow-up period, and diuretic dose was left up to the treating clinician and therefore may not have been consistent across the study population. For our ancillary study specifically, there was a high rate of drop out, where patients had baseline labs collected but did not return for follow-up lab collection, despite the option to have labs done close to their home at a Quest collection site and encouragement from study staff to return for follow-up. Further, the early termination of the main trial required a transition to an open-label registry where participants had similar inclusion and exclusion criteria to the main study but were not randomly assigned to furosemide or torsemide. We accounted for both the lack of randomization in a subset of our cohort and the potential for selection bias as the result of dropout using IPW. However, IPW may not fully account for unmeasured confounding. In addition, we performed sensitivity analyses using the RCT cohort alone, though given the small numbers, the sensitivity analyses may be underpowered. We recognize that the modeling for the IPW is complex, and thus we have published the annotated code for the analyses.^13^ And finally, our study focused on collection of bio-specimen data. For the patients in the RCT cohort, we were able to merge clinical data from the main study, but for the patients in the observational cohort, we only had baseline clinical data from the time of enrollment, and did not have outcome data, therefore we cannot determine if the change in NT-proBNP, particularly to a level < 1000 NT-proBNP was associated with a better prognosis as shown in prior HF studies.^7,37,38^

These results compel further study into these subgroups of patients. Does the differential change in NT-proBNP between the diuretics in each group translate into different outcomes? Further, are there other biomarkers that can be measured that may prognosticate the efficacy of one diuretic over another?

In conclusion, patients with a higher NT-proBNP, GDF-15, cystatin C, and creatinine, biomarkers of heart failure severity and renal dysfunction, at hospital discharge had a more robust lowering of NT-proBNP at 90 days with furosemide treatment compared to torsemide treatment.

## Data Availability

Annotated code illustrating the analysis workflow and generation of figures and tables, but not individual level data, is available to provide additional detail on implementation and to support adaptation of these methods in future work.

https://doi.org/10.5281/zenodo.23431682

## Acknowledgements

The authors used Codex with the GPT-6 Astra model (OpenAI) to assist with developing and revising analysis code, conducting statistical analyses, and preparing tables and figures. The study statisticians reviewed the analysis code and results. All authors reviewed and approved the final manuscript, including all AI-assisted content, and retained responsibility for methodological decisions, interpretation of the results, and conclusions. The authors take full responsibility for the integrity of the data and the accuracy and authenticity of all content, including material prepared with AI assistance.

## Ethics Statement

The Inova Schar Heart and Vascular Institute served as the coordinating center for the ancillary study. WIRB (Western Institutional Review Board) was the IRB for the coordinating center, IRB protocol #20202344. The IRB of each participating institution gave ethical approval for this work. For the initial ancillary study, there were 14 activated sites (Inova, Sentara, Yale, Ochsner, Northwell, Baltimore VA, University of Minnesota, Cleveland Clinic, Henry Ford, Novant, Mount Sinai, University of Florida at Gainesville, University of North Carolina, and Duke). For the extension registry, there were seven activated sites (Inova, Sentara, Ochsner, Northwell, Baltimore VA, University of North Carolina, and Duke).

## Abbreviations

BH: Benjamini–Hochberg
GDF-15: growth differentiation factor 15
HF: heart failure
hs-CRP: high sensitivity C-reactive protein
hs-cTnI: high sensitivity troponin I
hs-cTnT: high sensitivity troponin T
IPW: inverse probability weighting
MAR: missing at random
NT-proBNP: N-terminal pro brain natriuretic peptide
RCT: randomized controlled trial

